# Confirmed microfilaraemia one or two years post triple-drug therapy: implications for lymphatic filariasis surveillance in Samoa

**DOI:** 10.64898/2026.12.24.26371408

**Authors:** Helen J. Mayfield, Shannon M. Hedtke, Patricia M. Graves, Selina Ward, Angus McLure, Sebastian Vernal, Millicent Opoku, Robert Thomsen, Satupaitea Viali, Colleen L. Lau

## Abstract

In 2017, the World Health Organization (WHO) began recommending mass drug administration (MDA) for lymphatic filariasis (LF) using a triple-drug combination of ivermectin, diethylcarbamazine and albendazole (IDA). In 2025, we assessed antigen (Ag) and microfilaria (Mf) status among previously Mf-positive participants (index cases) in Samoa, including those who had received directly observed treatment following surveys in 2023 and/or 2024. LF Ag was detected using Q Filariasis Antigen Tests, and thick-film blood slides were examined microscopically for Mf. We assessed changes in Mf density with paired t-tests on log(Mf + 1)-transformed densities, and the association between Mf status of index cases in 2025 and Mf status of their household members using logistic regression. Of 446 participants with valid Ag results, 73 were index cases and 373 were household members. Among the 62 index cases who previously received directly observed IDA, 44 (71.0%) were Ag-positive and 19 (30.6%) were Mf-positive at follow-up in 2025, including two who were Ag-negative. Geometric mean Mf density decreased by 99.2% and 98.7% in the 2023 and 2024 treatment groups, respectively (both p < 0.001). Household members living with an index case who was Mf-positive in 2025 had over four times higher odds of Mf-positivity than household members of those index cases who had become Mf-negative (OR 4.5, 95% CI 1.4–14.0). These findings highlight the need to complement national MDA with targeted follow-up testing and management of Mf-positive individuals, together with screening of their household members.

## 1 Introduction

Despite the substantial burden of neglected tropical diseases (NTDs) on some of the world’s poorest and most marginalised populations, NTD prevention and control remains chronically under-resourced within national and global health systems [1]. Lymphatic filariasis (LF) is a widely endemic, mosquito-borne NTD that damages the lymphatic system and can cause lymphoedema and scrotal hydrocoele, resulting in chronic pain, disability, stigma and financial hardship [2-4]. By 2026, only half of the 16 Pacific Island countries and territories (PICTs) classified as LF-endemic under the World Health Organization (WHO) Pacific Programme for the Elimination of LF (PacELF) had achieved elimination of the disease as a public health problem [5]. In the remaining eight PICTs, transmission of the *Wuchereria bancrofti* parasite persists [1], despite decades of elimination efforts.

A key challenge for LF elimination programmes is that individuals with asymptomatic microfilaraemia are not only susceptible to developing long-term morbidity, but are also infectious to mosquito vectors and can sustain transmission [6]. In populations that are not routinely tested, this makes it difficult to identify and treat all individuals contributing to ongoing transmission. Consequently, repeated mass drug administration (MDA) to entire at-risk populations remains the key intervention used to break the transmission cycle [6]. However, this strategy may be ineffective where MDA coverage or the number of rounds is insufficient, or if microfilaraemia persists or recurs after treatment [7, 8].

In settings where two-drug MDA (albendazole plus either ivermectin or diethylcarbamazine) has been insufficient for reaching elimination target thresholds, the WHO recommends annual triple-drug MDA using ivermectin, diethylcarbamazine, and albendazole (IDA) [9]. In one Samoan study, directly observed, weight-based treatment with IDA achieved rapid clearance of microfilaria (Mf) by day 7 in 12 of 13 participants and by day 30 in the remaining participant [10]. However, this rapid initial clearance [10] did not translate to sustained clearance in all individuals, with longitudinal follow-up identifying Mf-positive individuals after one or even two directly observed IDA treatments [7, 11]. Rapid Mf clearance (by 7 days) following a single, directly observed dose of IDA was demonstrated in Papua New Guinea [12] and, in a larger trial, 96% of participants receiving IDA remained Mf-free at 12 months, with clearance largely sustained at 24 and 36 months [13]. However, in Fiji, only 62.5% of Mf-positive participants treated with IDA were Mf-free at 12 months [14].

These observations of persistent microfilaraemia after IDA in Samoa and Fiji raise the question of whether ongoing post-treatment follow-up testing and treatment of Mf-positive individuals are needed and would be an effective use of resources to strengthen LF surveillance. In addition, evidence of strong household and geographic clustering of LF in Samoa [15, 16] suggests that household members of Mf-positive individuals should be included in this follow-up. In this study, we revisited individuals (index cases) in Samoa who had tested Mf-positive in at least one of the previous surveys conducted between 2018 and 2024, together with members of their households. Many of the index cases received directly observed treatment with IDA following the survey in which they were observed as Mf-positive [8, 11, 17]. The objectives were to assess: (i) the proportion of index cases who were Mf-positive in 2025, one or two years post-treatment; and (ii) whether household members of index cases who were Mf-positive in 2025 had higher Ag and Mf prevalence than household members of index cases who had become Mf-negative in 2025. These findings will inform whether post-treatment follow-up of Mf-positive individuals and targeted testing and follow-up of their household members should be incorporated into LF surveillance and elimination strategies in Samoa and other similar settings.

## 2 Methods

### 2.1 Study setting

Samoa is a Pacific Island nation of approximately 200,000 people [18]. The majority of the population resides on the large islands of Upolu, where the capital Apia is located, or Savai’i. Two smaller inhabited islands, Apolima and Manono Island, are situated between Upolu and Savai’i in the Apolima Strait. Nationwide control efforts for LF have been ongoing since 1965 [19]. Under PacELF, Samoa conducted eight nationwide rounds of two-drug MDA using diethylcarbamazine and albendazole between 1999 and 2011, followed by two targeted rounds in the Northwest Upolu region in 2015 and 2017 [19]. Nationwide triple-drug MDA was subsequently conducted in August 2018 [20] and September 2023 [21].

### 2.2 Recent LF surveillance in Samoa

There is currently no routine monitoring or surveillance for LF in Samoa, but the Ministry of Health has been highly supportive in facilitating the Surveillance and Monitoring to Eliminate LF from Samoa (SaMELFS) operational research programme. Prior to 2025, SaMELFS had conducted four LF surveys in Samoa. Two nationally representative surveys were conducted in 2018 (1-3 months post-MDA) and 2019 (7-9 months post-MDA), which covered 35 primary sampling units (PSUs), each consisting of one or two villages. There were 3,940 participants enrolled in 2018 [15] and 4,290 in 2019 [16]. Smaller surveys were completed in 2023 and 2024, which included community-based household surveys in eight targeted PSUs on Upolu [8, 17, 22], selected from the 35 PSUs sampled in the 2018 and 2019 surveys.

In addition to the community surveys of randomly selected households in these eight PSUs, the 2023 and 2024 surveys also revisited participants who had tested Ag-positive in previous surveys (including from outside the eight targeted PSUs) [7] and conducted targeted sampling of their near-neighbours [8]. In 2019, 13 of the 18 Mf-positive participants first identified in 2018 received directly observed treatment and all were confirmed to be Mf-negative within 30 days [10]. These participants were followed up again in each of the subsequent surveys and received directly observed treatment in years when they tested Ag-positive [10, 11]. The timing for previous surveys relative to both the 2018 and 2023 rounds of triple-drug MDA is given in Supplementary Table S1. Participants in all surveys were aged five years or over at the time of their first enrolment in the study.

### 2.3 Survey design

In July 2025, we attempted to locate and retest 126 index cases, Mf-positive participants identified in previous surveys (Table 1). Seven of these index cases were first identified as Mf-positive in 2018 and confirmed as Mf-negative within one month of treatment in 2019. The remaining potential index participants for 2025 were identified as Mf-positive in 2023 and/or 2024. Of these 119 people, 36 were first identified as Mf-positive in 2019 but received no treatment because an MDA was, at that time, planned for 2019. Prior to the 2025 survey, index cases had therefore each received zero to three doses of directly observed treatment with IDA through study participation. They may also have received treatment as part of the national MDA in 2018 or 2023.

**Table 1.** Potential and enrolled index participants for the 2025 Surveillance and Monitoring to Eliminate Lymphatic Filariasis from Samoa (SaMELFS) survey, indicating the previous SaMELFS surveys they participated in.

|  | Number of index cases |  |  | Years participated in previous surveys |  |  |
|  | Potential index cases | Index cases tested in July 2025 | September-November 2018 | March - May 2019 | March 2023 | July 2024 |
|---|---|---|---|---|---|---|
|  | 6 | 5 | ✓ | ✓ | ✓ | ✓ |
|  | 1 | 1 | ✓ | ✓ | ✓ |  |
|  | 2 | 1 |  | ✓ | ✓ | ✓ |
|  | 34 | 17 |  | ✓ | ✓ |  |
|  | 7 | 6 |  |  | ✓ | ✓ |
|  | 49 | 26 |  |  | ✓ |  |
|  | 27 | 17 |  |  |  | ✓ |
| Total | 126 | 73 |  |  |  |  |

Household surveys were conducted over four weeks in July 2025, in collaboration with the Ministry of Health of Samoa and field teams from the Samoa Red Cross Society. The teams attempted to contact index cases (or, for those under 18, their parents or guardians) by phone, and if this was unsuccessful, visited the location of the household based on the GPS coordinates collected in previous surveys. If neither the phone contact nor the household visit was successful, the team asked members of the neighbouring houses and local community.

People who lived in the same household as an index case were also recruited. Household members were eligible to participate if they considered the house their main place of residence, or had slept at the residence within the last week. For households with extended family members present, anyone who shared the same main kitchen as the index participant was eligible. If the index participant was not available, most often due to overseas emigration, consenting household members were still eligible to participate.

### 2.4 Sample collection and processing

Participants or their guardians were provided with a participant information sheet and given the opportunity to ask questions before providing written informed consent. A questionnaire on demographics and travel patterns was administered in Samoan or English according to participant preference. Questionnaire results and the GPS coordinates of the houses were collected using EpiCollect5 software [23]. Ag testing with Q Filariasis Antigen Tests (QFAT; SD Biosensor, Suwon, South Korea) was conducted during the household visits from a ∼500 µL finger prick blood sample collected into a BD heparin Microtainer^®^. Twenty µL of blood was pipetted onto the QFAT test strip well and read at ten minutes, as per manufacturer’s instructions. After the Ag test, the remaining blood in the microtainer was returned to the field laboratory and refrigerated for up to 48 hours. Two thick-film blood slides of 60 µL each (3 lines of 20 µL) [24] were prepared for any Ag-positive participants, as well as a random selection of index cases who were Ag-negative in 2025, but who had an Ag-positive household member. Any Ag-negative samples that were found to be Mf-positive were retested for Ag and Mf using a new sample collected during a subsequent visit. Slides were returned to Australia, stained using Giemsa (Merck KGaA, Darmstadt, Germany) and examined microscopically for Mf, with a different reader examining each slide set. Slides were re-read if the readers disagreed on Mf-positivity or if their Mf counts differed by more than 10%.

### 2.5 Treatment

As in previous years, we attempted to provide all Ag-positive participants with a single dose of the standard weight-based IDA regimen used during MDA in Samoa (Supplementary Table S2). Where medication and qualified staff were available, directly observed treatment was administered during the first household visit. In other instances, staff from the Samoa Ministry of Health made a return visit within six months, accompanied where possible by a member of the Samoa Red Cross Society to assist with record keeping. In some cases, particularly in Savai’i, participants were asked to attend a clinic to receive directly observed treatment. Treatment consent forms and records of directly observed treatment administered by the Ministry of Health were provided to the research team. Follow-up intervals for treatment were calculated from survey dates rather than individual treatment dates to account for variation in the timing of treatment administration.

### 2.6 Statistical analysis

Descriptive statistics were used to summarise participant characteristics in 2025. Index participants were classified according to their previous survey results and recorded directly observed treatment history. All statistical analyses were conducted using R version 4.4.3 (R Foundation for Statistical Computing, Vienna, Austria). Statistical significance was defined as p < 0.05. All Ag-negative participants who did not have slides were assumed to be Mf-negative. **Ag and Mf status among index cases**

Ag-positivity and Mf-positivity were summarised for index cases with valid 2025 Ag results. Mf prevalence was calculated using confirmed Mf-positive results. Differences in Ag and Mf status between surveys were examined using individual testing and treatment histories.

#### Comparison of Mf density between years

The geometric mean Mf density of treated index cases was calculated separately for those who received directly observed treatment in 2023 (n = 49) and those who received treatment in 2024 but not in 2023 (n = 13). Participants treated in both years (n = 5) were included in the 2023 treatment group only. The geometric mean Mf density in the treatment year (2023 or 2024) was compared with the value observed in 2025. The same analysis was also conducted for index cases treated in 2023 who remained Mf-positive in 2025 (n = 13). The geometric mean was calculated as exp (mean(log(Mf + 1))) − 1 to accommodate zero values. Changes between years in the geometric means of the Mf density for each group were assessed using paired t-tests on log(Mf + 1)-transformed densities, with 95% confidence intervals calculated for the mean paired differences.

#### Household members

Ag-positivity and Mf-positivity among household members were calculated with 95% exact binomial confidence intervals. Associations between index-case infection status and household-member Ag-positivity and Mf-positivity were assessed using mixed-effects logistic regression (lme4 package [25]), with household included as a random intercept to account for clustering. Households were stratified into four mutually exclusive groups according to the Ag and Mf status of their index cases in 2025: (i) at least one Mf-positive index case; (ii) at least one index case who was Ag-positive but all index cases Mf-negative; (iii) all index cases Ag-negative and Mf-negative and (iv) no index cases tested in 2025.

Households with more than one index case were allocated to the Mf-positive household group if any index case was Mf-positive in 2025, with the same strategy applied to antigen status.

Separate mixed-effects logistic regression models were used to evaluate the difference in household-member Ag and Mf prevalence based on the 2025 Ag and Mf status of the index cases. Odds ratios were calculated for the Ag and Mf prevalence of household members of Ag-positive/Mf-negative index cases and those living with Ag-negative/Mf-negative index cases. Additional models were used to compare Ag and Mf prevalence in households with at least one Mf-positive index case against those with Mf-negative index cases only. Crude Ag and Mf prevalence were reported to describe observed infection prevalence among enrolled household members, rather than adjusting by age and sex to estimate population-level prevalence. Age standardisation was not undertaken because the targeted sampling design meant that groups were not considered representative of the general population. Associations were reported as odds ratios (ORs) with Wald 95% confidence intervals.

### 2.7 Ethics

Ethics approval was granted by the Samoa Ministry of Health, The University of Queensland Human Research Ethics Committee (protocol 2025/HE000877), and the La Trobe University Human Research Ethics Committee. Written informed consent was obtained from all participants or their parents or guardians for participants under 18 years of age.

## 3 Results

In 2025, 452 participants were tested, with valid Ag results available for 446 (98.7%). Field teams enrolled 74 (58.7%) of the 126 potential index cases and obtained valid Ag results for 73 of these (Table 1). Index cases were enrolled in all four regions of Samoa (Apia Urban Area: n = 7, North-West Upolu: n = 49, Rest of Upolu: n = 11 and Savai’i: n = 6). The average age among index cases with valid Ag results was 47.5 years (range 7 – 85 years) and 55 (75.3%) were male.

A total of 76 households were included in the 2025 survey: 12 in which only the index case was enrolled, 50 in which the index case and at least one household member were enrolled, and 14 in which household members were enrolled but the index case was unavailable. In total, 373 household members had valid Ag results, including 280 (75.1%) from households in which the index case was tested in 2025. The average age among household members was 26.7 years (range 5–90 years), and 150 (40.2%) were male. Two Ag-positive household members for whom blood slides were not examined were excluded from analyses of Mf-positivity.

### 3.1 Ag and Mf status among index cases

Of the 73 index cases with valid Ag results in 2025, 52 (71.2%) were Ag-positive, of whom 20 (38.5%) were Mf-positive. Blood slides were also prepared for six of the 21 Ag-negative index cases, of whom two were Mf-positive. This brought the total number of Mf-positive index cases to 22 (30.1% of enrolled index cases with valid Ag tests). As not all Ag-negative participants had blood slides prepared, this represents an estimate of minimum Mf prevalence among previously Mf-positive index cases.

### 3.2 Index cases first enrolled in 2018

We located seven of the potential index cases who were first enrolled in 2018 (Table 2). Six agreed to participate, including one person who had declined in 2024. The seventh participant was unable to be enrolled as they had moved overseas. In 2025, four of these six index participants were Ag-positive, and one remained Mf-positive despite directly observed IDA treatment in 2019, 2023 and 2024.

**Table 2.** Antigen (Ag), microfilaria (Mf) and directly observed treatment (DOT) history for the index cases first identified as Mf-positive in Samoa in 2018. Ag-negative participants without slides prepared were assumed to be Mf-negative. All participants received DOT in 2019 and were confirmed Mf-negative within 30 days.

| Age in 2023 | Sex | March 2023 |  |  |  | July 2024 |  |  | July 2025 |  |  |
|  |  | Ag-pre DOT | Mf density pre-DOT (Mf/mL) | DOT | MDA | Ag-pre DOT | Mf density pre-DOT (Mf/mL) | DOT | Ag-pre DOT | Mf density pre-DOT (Mf/mL) | DOT |
|---|---|---|---|---|---|---|---|---|---|---|---|
| 64 | M | POS | 841.7 | YES | YES | POS | 125 | YES | POS | 5.6 | YES |
| 49 | M | POS | 83.3 | YES | NO | POS | 50.0 | NO | POS | 0.0 | YES |
| 55 | M | POS | 50.0 | YES | YES | POS | 0.0 | YES | NEG | Not tested | NO |
| 56 | F | POS | 8.3 | NO | YES | POS | 0.0 | YES | POS | 0.0 | YES |
| 57 | F | NEG | Not tested | NO | YES | NEG | Not tested | NO | NEG | Not tested | NO |
| 50 | F | NEG | No data | NO | DNP | DNP | DNP | DNP | POS | 0.0 | YES |

*POS = Positive test results, NEG = Negative test results, DOT = directly observed treatment with triple-drug therapy, MDA = self-reported participation in September 2023 mass drug administration round, DNP = Did not participate.*

### 3.3 Index cases treated in 2023 and/or 2024

Of the 49 index participants who were Mf-positive in 2023 and received directly observed IDA treatment that year, 13 (26.5%) were observed to be Mf-positive in 2025 (Fig. 1, Supplementary Tables S3 and S4). Only 15 (30.6%) had become Ag-negative/Mf-negative by 2025, despite receiving one or two doses of directly observed IDA. Four index participants who tested Mf-positive in 2023 did not have recorded directly observed treatment that year. As these participants may have received IDA during the 2023 national MDA, their subsequent Ag and Mf status cannot be reliably interpreted in relation to treatment (Supplementary Tables S3 and S4). Of the 13 participants who first tested Mf-positive in 2024 and received directly observed treatment that year, 12 (92.3%) remained Ag-positive and six (46.2%) remained Mf-positive 12 months later.

**Fig. 1.**
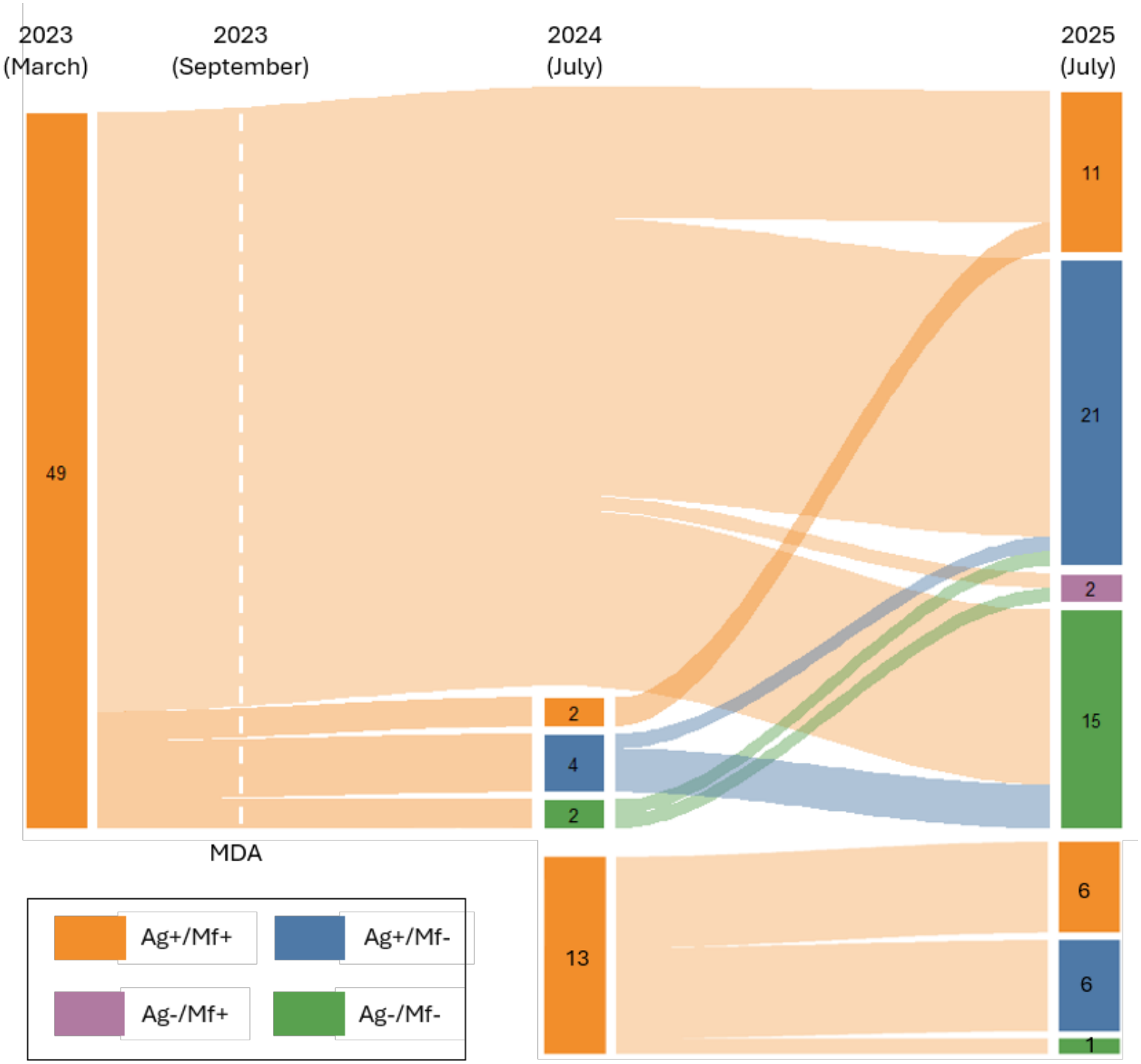
Antigen (Ag) and microfilaria (Mf) transitions for index cases in Samoa who received directly observed treatment (DOT) with triple-drug therapy in 2023 and/or 2024. Five participants received treatment in both years. Ag-negative participants who did not have slides prepared were assumed to be Mf-negative and did not receive treatment in 2024. Triple-drug mass drug administration (MDA) was delivered in September 2023.

**Fig. 2.**
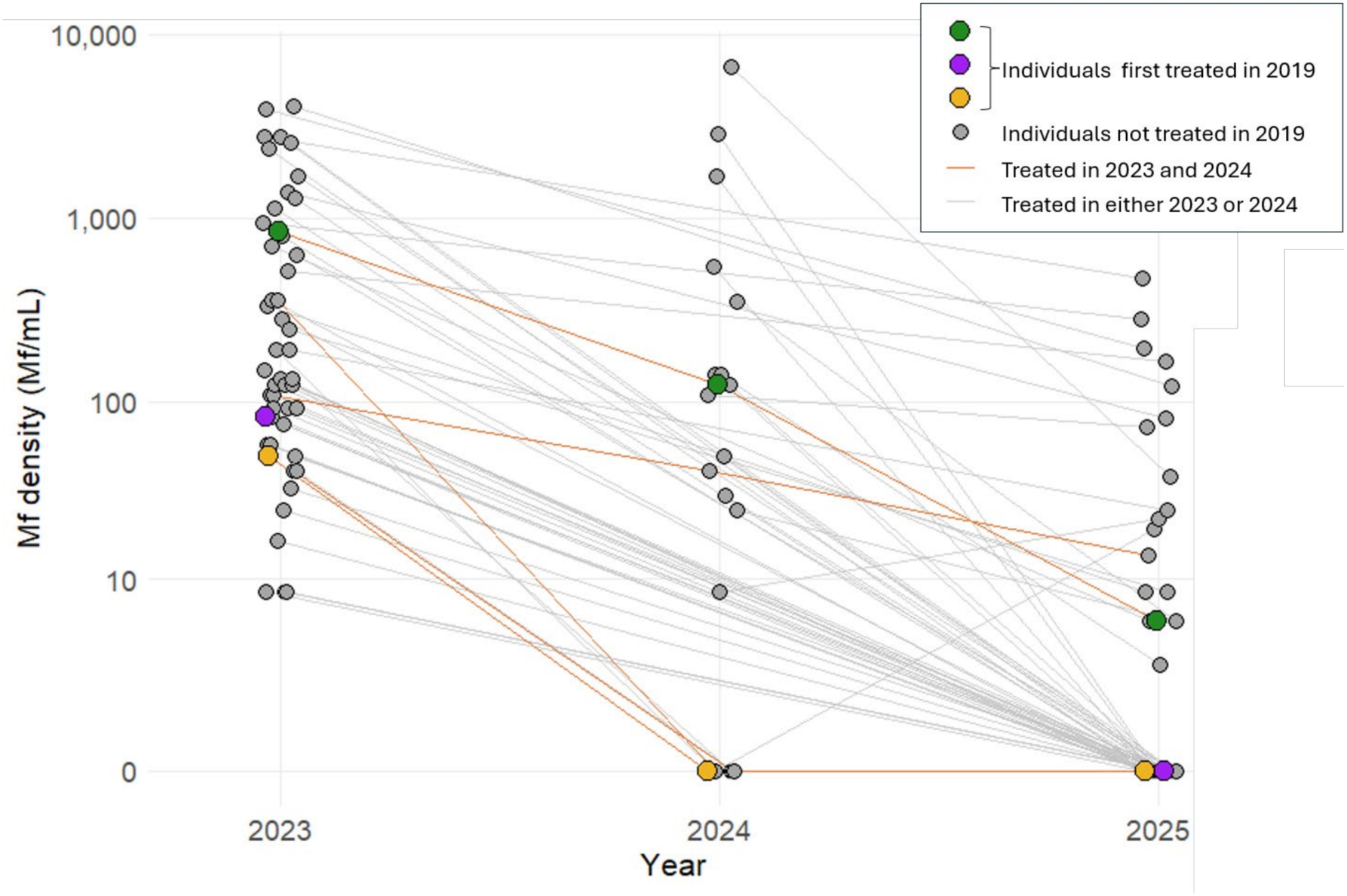
Changes in microfilarial (Mf) density (Mf/mL) among 62 index participants in Samoa who were Mf-positive and received directly observed triple-drug treatment in 2023 and/or 2024. Mf density is plotted on a logarithmic scale after adding 1 to all values to accommodate zero densities. Values are provided in Supplementary Table S5.

Combined, these results show that of the 62 index cases who were Mf-positive in 2023 and/or 2024, and who received at least one dose of directly observed IDA, 19 (30.6%) were Mf-positive within 28 months. This included at least eight (12.9%) who were Mf-positive 12 months post-treatment (six first tested in 2024 and two first tested in 2023).

### 3.4 Mf density post-treatment

Mf density decreased post-IDA in all index cases except one, for whom Mf density increased from eight Mf/mL in 2024 to 22 Mf/mL in 2025 (*Fig*. *2*, Supplementary Table S5). In 2025, for the 49 index cases who received directly observed IDA treatment in 2023, the modified geometric mean Mf density decreased by 99.2% from 205.5 to 1.7 Mf/mL (mean log change -4.3; 95% CI=-4.8 to -3.8). For the 13 index cases who received directly observed IDA treatment in 2024 but not 2023, the modified geometric mean Mf density decreased by 98.7% from 196.1 to 2.5 Mf/mL (mean log change -4.0; 95% CI=-5.6 to -2.5). The modified geometric mean Mf density for the 13 index cases who were treated in 2023 and were Mf-positive in 2025 decreased by 93.9% from 675.1 Mf/mL at baseline to 41.1 Mf/mL (mean log change -2.8; 95% CI=-3.5 to -2.1). All three reductions were statistically significant (p < 0.001).

### 3.5 Mf-positivity following multiple treatments

Seven index cases enrolled in 2025 had received two or more do*s*es of IDA via directly observed treatment over the previous three surveys (Table 3). Of these participants, two were Mf-positive in 2025: one following three doses (2019, 2023 and 2024) and one following two doses (2023 and 2024).

**Table 3.** Treatment history (directly observed treatment – DOT) and microfilarial (Mf) density (Mf/mL) in index cases who received multiple doses of directly observed treatment between 2019 and 2024. Triple-drug mass drug administration (MDA) took place in August 2018 and September 2023.

| March – May 2019 |  |  | March 2023 |  |  | July 2024 |  |  | July 2025 |  |
| Ag | Mf density | DOT | Ag | Mf density | DOT | Ag | Mf density | DOT | Ag | Mf density |
|---|---|---|---|---|---|---|---|---|---|---|
| POS | 791.7 | YES | POS | 841.7 | YES | POS | 125.0 | YES | POS | 5.6 |
| POS | 66.7 | YES | POS | 83.3 | YES | POS | 50.0 | NO | POS | 0 |
| POS | 66.7 | YES | POS | 8.3 | NO | POS | 0 | YES | POS | 0 |
| POS | 33.3 | YES | POS | 50 | YES | POS | 0 | YES | NEG | Not tested |
| DNP | DNP | DNP | POS | 108.3 | YES | POS | 41.7 | YES | POS | 13.9 |
| DNP | DNP | DNP | POS | 358.3 | YES | POS | 0 | YES | NEG | Not tested |
| DNP | DNP | DNP | POS | 41.7 | YES | POS | 0 | YES | POS | 0 |

*Ag = antigen, DNP = Did not participate, POS = Positive, NEG = Negative. Purple = Ag-positive, orange = Mf-positive, green = Ag-negative or Mf-negative, blue = received DOT following survey, yellow = DOT not received following survey.*

### 3.6 Household members

Household members living with at least one index case who was Mf-positive in 2025 (n = 128) had significantly higher odds of both Mf-positivity (OR 4.5, 95% CI 1.4–14.0) and Ag-positivity (OR 2.3, 95% CI 1.1–4.7) compared to those living in households where all tested index cases were Mf-negative in 2025 (n = 152 for Ag and n = 150 for Mf). Among households where all index cases were Mf-negative in 2025, there was no evidence that household members’ Ag- or Mf-positivity differed according to the index case’s 2025 Ag status (Ag-positivity: OR 1.3, 95% CI 0.4–4.4, p = 0.699; Mf-positivity: OR 1.3, 95% CI 0.1–13.2, p = 0.804). Ag and Mf results for household members are given in Table 4.

**Table 4.** Antigen (Ag) and microfilaria (Mf) status among household members of index participants for the Surveillance and Monitoring to Eliminate Lymphatic Filariasis from Samoa (SaMELFS) 2025 survey. Households with at least one Mf-positive (Mf+) index case were classified as Mf-positive. Households where only the index case was tested are not included.

| Ag and Mf status of index in 2025 | Number of households | Number of household members | Ag-positivity in household members |  | Mf-positivity in household members |  |
|  |  |  | Positive (n) | Crude prevalence (%, 95% CIs) | Positive (n) | Crude prevalence (%, 95% CIs) |
|---|---|---|---|---|---|---|
| Mf+ | 18 | 128 | 26 | 20.3 (13.7–28.3) | 14 | 10.9 (6.1–17.7) |
| Ag+/Mf- | 19 | 105 | 11 | 10.5 (5.3–18.0) | 3 | 2.9 (0.6–8.2) |
| Ag-/Mf- | 13 | 47 | 4 | 8.5 (2.4–20.4) | 1 | 2.2 (0.1–11.5) |
| Index not tested | 14 | 93 | 14 | 15.1 (8.5–24.0) | 3 | 3.2 (0.7–9.1) |
| Total | 64 | 373 | 55 | 14.7 (11.3–18.8) | 21 | 5.7 (3.5–8.5) |

*Mf+ = Mf-positive, Mf- = Mf-negative, Ag+ = Ag-positive, Ag- = Ag-negative. Two Ag-positive household members without microscopy results were excluded from Mf analyses, one each from the Ag+/Mf− and Ag−/Mf− index groups.*

## 4 Discussion

Microfilaraemia was observed in over one quarter of index cases 12–28 months after receiving directly observed treatment with IDA, raising concerns about the extent to which one or two doses of IDA provide sustained clearance of microfilaraemia in Samoa under ongoing transmission conditions.

Although one or two directly observed doses of IDA using the recommended weight-based regimen did not consistently produce sustained Mf clearance, Mf density was significantly reduced across the group, with only a single treated individual not demonstrating a reduced Mf density. In addition, household members of index cases who were Mf-positive at follow-up in 2025 also had 4.5 times higher odds of Mf-positivity compared to those living with index cases who had become Mf-negative by 2025. These findings demonstrate the importance of post-treatment monitoring of Mf-positive individuals and their household members to reduce the risk of clinical complications and ongoing transmission.

It is well established that the treatments currently recommended for LF MDA, including IDA, do not reliably kill or sterilise all adult worms, which may remain reproductively active for several years [9, 13]. However, the proportion of index cases in this study who were Mf-positive 12–28 months after receiving directly observed treatment with IDA was considerably higher than reported in the original clinical trials for triple-drug therapy in Papua New Guinea, where only 4% of previously Mf-positive participants were Mf-positive at 12, 24 and 36 months following a single dose of IDA [13]. A subsequent five-year follow-up found that only one of 36 participants (2.8%) was Mf-positive [26]. Our results more closely mirror those observed in Fiji, which reported substantially lower clearance following IDA, with 37.5% of previously Mf-positive participants testing Mf-positive at 12 months [14]. A clinical trial in Côte d’Ivoire also reported similar results, with Mf-positivity in 29% and 39% of previously Mf-positive participants at 12 and 24 months, respectively, following a single dose of IDA [27]. Collectively, these findings suggest that the high rates of sustained Mf clearance observed in the original IDA trials in Papua New Guinea may not be consistently achievable across different LF-endemic settings.

Existing evidence from Samoa has shown there is a high prevalence of infected vectors in many residential areas [17, 28] as well as an association between the prevalence of infected mosquitoes and human Mf prevalence at the household level [29]. The high Mf prevalence in household members of index cases who were Mf-positive in 2025 may therefore reflect either local transmission via mosquito vectors from the index case to their household members (or vice versa) or a shared exposure to infected mosquitoes. Regardless of the mechanism, this finding demonstrates that Mf-positive individuals could provide an efficient starting point for locating additional infections through targeted household surveillance. This is consistent with earlier studies showing that reactive case detection can improve surveillance efficiency compared with random sampling [8]. It also highlights the potential value of complementing MDA rounds with environmental or behavioural interventions to reduce mosquito exposure and transmission [30, 31].

An incidental finding from this study was low-density Mf in two of the six Ag-negative index cases who had slides read. This is contrary to the standard assumption that Ag-negative people are not expected to be infectious and has potential implications for determining the cut-offs used to decide when to stop or start an MDA programme. Further investigations, including additional data collection and ELISA testing of the two discordant blood samples, are being carried out to clarify this observation.

There are several limitations on these findings. Not all previously identified Mf-positive individuals could be followed up in 2025, and those who were successfully located and enrolled may not be representative of the original cohort. Additionally, consistent with standard LF surveillance practices [6, 17], not all samples from Ag-negative participants underwent microscopy, and therefore Mf prevalence may have been underestimated, particularly given that two of the six Ag-negative index cases examined were Mf-positive. Furthermore, the results consider only directly observed treatment and do not account for additional IDA doses that participants may have received by participating in the 2018 and 2023 rounds of triple-drug MDA. Finally, it is not possible to determine whether Mf detected in 2025 represented recrudescence from surviving adult worms or reinfection following treatment, particularly for those participants treated only in 2023, for whom 28 months had elapsed between treatment and follow-up testing. Previous findings from Samoa suggest that recrudescence may contribute to high rates of post-treatment Mf-positivity [7]. Recent advances in parasite genomics may provide opportunities to explore this [32-34]. Strain differences in *W. bancrofti*, perhaps including longer-lived adult worms or lower susceptibility to treatment, also cannot be ruled out as potential explanations for unexpectedly high persistence of Mf-positivity one to two years after directly observed treatment with weight-based dosing.

As Samoa progresses towards LF elimination, sustained surveillance will be critical to identifying infections that may otherwise remain undetected and contribute to ongoing transmission. Although IDA substantially reduced Mf density in treated individuals, and therefore potentially reduced transmission at a population level, the detection of microfilaraemia in individuals 12 and 28 months after treatment, including in people who received multiple doses, has important implications for ongoing LF transmission in Samoa. To identify potential sources of residual transmission, existing LF-elimination interventions should be complemented by ongoing monitoring, retesting and retreatment of previously Mf-positive individuals, together with screening of their household members. Integrating these activities into existing health programmes may improve feasibility [35, 36], but further operational research is needed to determine the optimal frequency of follow-up, diagnostic approaches and cost-effectiveness of sustained surveillance. Establishing these surveillance practices now will provide a foundation for sustained monitoring after Samoa achieves validation of LF elimination as a public health problem.

## Supplementary Material

**Supplementary Table S1**. Timeline of Surveillance and Monitoring to Eliminate Lymphatic Filariasis from Samoa (SaMELFS) surveys in relation to the 2018 and 2023 rounds of triple-drug mass drug administration (MDA).

**Supplementary Table S2**. Weight-based dosing schedule for triple-drug therapy used during mass drug administration rounds in 2018 and 2023 in Samoa.

**Supplementary Table S3**. Test results and observed treatment history for microfilaria-positive (Mf-positive) index cases who participated in the 2025 Surveillance and Monitoring to Eliminate Lymphatic Filariasis from Samoa (SaMELFS) survey.

**Supplementary Table S4**. Test results and observed treatment history for microfilaria-negative (Mf-negative) index cases who participated in the 2025 Surveillance and Monitoring to Eliminate Lymphatic Filariasis from Samoa (SaMELFS) survey.

***Supplementary Table S5***. Changes in microfilaria (Mf) density (Mf/mL) among 62 index participants in Samoa who were Mf-positive and received directly observed triple-drug treatment (IDA) in 2023 and/or 2024.

## Author Contributions

**Conceptualization**, HJM, SMH, PMG, AM and CLL; **methodology**, HJM, SMH, PMG, AM and CLL; **formal analysis**, HJM, AM and CLL; **investigation**, HJM, SMH, SW, AM, S Vernal and MO; resources, RT and S Viali; **data curation**, HJM, SW and AM; **writing—original draft preparation**, HJM and CLL; **writing—review and editing**, SMH, PMG, SW, AM, S Vernal, MO, RT and S Viali; visualization, HJM, SMH, PMG, AM and CLL; **supervision**, HJM and CLL; **project administration**, HJM, SMH and CLL; **funding acquisition**, HJM, SMH and CLL. All authors have read and agreed to the published version of the manuscript.

## Data Availability

Relevant data for index cases are provided in the Supplementary Materials. Given the small size of Samoan communities, sharing additional individual-level data could compromise participant confidentiality and breach the conditions of the study’s ethics approvals. Requests for access to additional de-identified individual-level data may be directed to The University of Queensland Human Research Ethics Committee, quoting protocol 2025/HE000877. Access is subject to ethical approval and appropriate data sharing agreements.

## Declaration of Generative AI use

ChatGPT (OpenAI, various versions including GPT-6) was used to assist with the development, debugging and review of R code for statistical analyses and data visualisation, and to support consistency checks between analytical outputs, tables and manuscript text. The authors reviewed and verified the code, analyses and reported results and take full responsibility for the accuracy and integrity of the work.

## Acknowledgements

We are extremely grateful to our colleagues and collaborators at the Samoa Ministry of Health, particularly Dr Benhur Matalavea and his team, for their support during the 2025 survey and assistance with follow-up treatment. This work would not have been possible without our colleagues at the Samoa Red Cross Society and their dedication to their communities and continued efforts supporting field surveys, especially Secretary General Namulauulu Tautala Mauala, Nixon Norman Mataia, Brenda Koon Wai You, Alesi Samuelu, and Shem Lepale. We also acknowledge the significant in-country support provided by Lepaitai Hansell at the World Health Organization (WHO) office in Apia, particularly her assistance with survey preparation, fieldwork and the provision of Q Filariasis Antigen Tests (QFATs). We thank colleagues at the WHO office in American Samoa for facilitating the provision of ivermectin for the 2025 survey. We thank Filipina Amosa-Lei Sam for her assistance with translating research documents from English to Samoan.

