## Supplementary material for "Confirmed microfilaraemia one or two years post triple-drug therapy: implications for lymphatic filariasis surveillance in Samoa"

**Supplementary Table S1.** Timeline of Surveillance and Monitoring to Eliminate Lymphatic Filariasis from Samoa (SaMELFS) surveys in relation to the 2018 and 2023 rounds of triple-drug mass drug administration (MDA).

**Supplementary Table S2.** Weight-based dosing schedule for triple-drug therapy used during mass drug administration rounds in 2018 and 2023 in Samoa.

**Supplementary Table S3.** Test results and observed treatment history for microfilaria-positive (Mf-positive) index cases who participated in the 2025 Surveillance and Monitoring to Eliminate Lymphatic Filariasis from Samoa (SaMELFS) survey.

**Supplementary Table S4.** Test results and observed treatment history for microfilaria-negative (Mf-negative) index cases who participated in the 2025 Surveillance and Monitoring to Eliminate Lymphatic Filariasis from Samoa (SaMELFS) survey.

***Supplementary Table S5.*** Changes in microfilaria (Mf) density (Mf/mL) among 62 index participants in Samoa who were Mf-positive and received directly observed triple-drug treatment (IDA) in 2023 and/or 2024.

**Supplementary Table S1.** Timeline of Surveillance and Monitoring to Eliminate Lymphatic Filariasis from Samoa (SaMELFS) surveys in relation to the 2018 and 2023 rounds of triple-drug mass drug administration (MDA).

| Year | Activity | Start date | End date |
| --- | --- | --- | --- |
| 2018 | Triple-drug MDA | 14 Aug | 26 Aug |
| 2018 | Human survey | 26 Sep | 09 Nov |
| 2019 | Human survey | 28 Mar | 17 May |
| 2023 | Human survey | 02 Mar | 24 Mar |
| 2023 | Triple-drug MDA | 16 Sep | 24 Sep |
| 2024 | Human survey | 25 Jul | 17 Aug |
| 2025 | Human survey | 01 Jul | 02 Aug |

**Supplementary Table S2.** Weight-based dosing schedule for triple-drug therapy used during mass drug administration rounds in 2018 and 2023 in Samoa.

| Weight range (kg) | Number of ivermectin tablets (3 mg) | Number of DEC tablets (100 mg) | Number of albendazole tablets (400 mg) | Total number of tablets |
| --- | --- | --- | --- | --- |
| <15 kg (or 2–4 years old) | 0 | 1 | 1 | 2 |
| 15–23 kg | 1 | 1 | 1 | 3 |
| 24–38 kg | 2 | 2 | 1 | 5 |
| 39–53 kg | 3 | 3 | 1 | 7 |
| 54–68 kg | 4 | 4 | 1 | 9 |
| 69–83 kg | 5 | 5 | 1 | 11 |
| 84–98 kg | 6 | 6 | 1 | 13 |
| 99–124 kg | 7 | 7 | 1 | 15 |
| >124 kg | 8 | 8 | 1 | 17 |

*Source: Samoa Ministry of Health. kg: kilogram; mg: milligram; DEC: diethylcarbamazine.*

**Supplementary Table S3.** Test results and observed treatment history for microfilaria-positive (Mf-positive) index cases who participated in the 2025 Surveillance and Monitoring to Eliminate Lymphatic Filariasis from Samoa (SaMELFS) survey. Mf density is in Mf/mL.

| Sex | March 2023 | | | July 2024 | | | July 2025 | | |
|---|---|---|---|---|---|---|---|---|---|
| | Ag | Mf density | DOT | Ag | Mf density | DOT | Ag | Mf density | DOT |
| M | POS | 842 | YES | POS | 125 | YES | POS | 6 | YES |
| F | POS | 108 | YES | POS | 42 | YES | POS | 14 | YES |
| M | POS | 192 | YES | NEG | . | . | NEG | 19 | YES |
| M | POS | 192 | YES | . | . | . | POS | 25 | YES |
| F | POS | 250 | YES | . | . | . | POS | 8 | YES |
| M | POS | 333 | YES | . | . | . | NEG | 8 | YES |
| F | POS | 517 | YES | . | . | . | POS | 167 | YES |
| M | POS | 700 | YES | . | . | . | POS | 6 | YES |
| M | POS | 942 | YES | . | . | . | POS | 283 | YES |
| F | POS | 1392 | YES | . | . | . | POS | 81 | YES |
| M | POS | 2775 | YES | . | . | . | POS | 469 | YES |
| M | POS | 3958 | YES | . | . | . | POS | 197 | YES |
| M | POS | 4100 | YES | . | . | . | POS | 122 | . |
| F | POS | 2292 | . | . | . | . | POS | 56 | YES |
| M | POS | . | . | . | . | . | POS | 11 | YES |
| M | . | . | . | POS | 350 | YES | POS | 6 | YES |
| M | . | . | . | POS | 6633 | YES | POS | 39 | YES |
| M | . | . | . | POS | 25 | YES | POS | 6 | YES |
| M | . | . | . | POS | 108 | YES | POS | 72 | YES |
| M | . | . | . | POS | 142 | YES | POS | 3 | YES |
| M | . | . | . | POS | 442 | . | POS | 103 | YES |
| M | . | . | . | POS | 8 | YES | POS | 22 | YES |

*DOT = directly observed treatment with triple-drug therapy, Ag = antigen, Mf = microfilaria, “.” = Did not participate or not tested/treated. Purple = Ag-positive, orange = Mf-positive, green = Ag-negative or Mf-negative, blue = received DOT following survey.*

**Supplementary Table S4.** Test results and observed treatment history for microfilaria-negative (Mf-negative) index cases who participated in the 2025 Surveillance and Monitoring to Eliminate Lymphatic Filariasis from Samoa (SaMELFS) survey. Mf density is in Mf/mL.

| Sex | March 2023 | | | July 2024 | | | July 2025 | | |
|---|---|---|---|---|---|---|---|---|---|
| | Ag | Mf density | DOT | Ag | Mf density | DOT | Ag | Mf density | DOT |
| F | POS | 8 | . | POS | 0 | YES | POS | 0 | YES |
| F | POS | 8 | YES | . | . | . | NEG | . | . |
| F | POS | 17 | YES | . | . | . | NEG | . | . |
| F | POS | 33 | YES | . | . | . | NEG | 0 | . |
| F | POS | 633 | YES | . | . | . | NEG | . | . |
| M | POS | 17 | . | NEG | . | . | NEG | . | . |
| M | POS | 50 | YES | POS | 0 | YES | NEG | . | . |
| M | POS | 50 | YES | . | . | . | NEG | 0 | . |
| M | POS | 75 | YES | . | . | . | NEG | . | . |
| M | POS | 83 | YES | . | . | . | NEG | . | . |
| M | POS | 92 | YES | . | . | . | NEG | . | . |
| M | POS | 108 | YES | . | . | . | NEG | . | . |
| M | POS | 133 | YES | POS | 0 | . | NEG | 0 | . |
| M | POS | 133 | YES | . | . | . | NEG | . | . |
| M | POS | 358 | YES | POS | 0 | YES | NEG | . | . |
| M | POS | 358 | YES | . | . | . | NEG | . | . |
| M | POS | 2783 | YES | . | . | . | NEG | 0 | . |
| F | POS | 8 | YES | . | . | . | POS | 0 | YES |
| F | POS | 42 | . | . | . | . | POS | 0 | . |
| F | POS | 58 | YES | . | . | . | POS | 0 | YES |
| F | POS | 150 | YES | . | . | . | POS | 0 | YES |
| F | POS | 283 | YES | . | . | . | POS | 0 | YES |
| F | POS | 1133 | YES | . | . | . | POS | 0 | YES |
| M | POS | 8 | YES | . | . | . | POS | 0 | . |
| M | POS | 25 | YES | . | . | . | POS | 0 | YES |
| M | POS | 42 | YES | POS | 0 | YES | POS | 0 | YES |
| M | POS | 42 | YES | NEG | . | . | POS | 0 | YES |
| M | POS | 58 | YES | . | . | . | POS | 0 | YES |
| M | POS | 83 | YES | POS | 50 | . | POS | 0 | YES |
| M | POS | 92 | YES | . | . | . | POS | 0 | YES |
| M | POS | 92 | YES | . | . | . | POS | 0 | YES |
| M | POS | 125 | YES | . | . | . | POS | 0 | YES |
| M | POS | 125 | YES | . | . | . | POS | 0 | YES |
| M | POS | 125 | YES | . | . | . | POS | 0 | YES |
| M | POS | 800 | YES | . | . | . | POS | 0 | YES |
| M | POS | 1300 | YES | . | . | . | POS | 0 | YES |
| M | POS | 1708 | YES | . | . | . | POS | 0 | YES |
| M | POS | 2400 | YES | . | . | . | POS | 0 | YES |
| M | POS | 2592 | YES | . | . | . | POS | 0 | YES |

Continued over page

Supplementary Table S4 (continued)

| Sex | March 2023 | | | July 2024 | | | July 2025 | | |
| --- | --- | --- | --- | --- | --- | --- | --- | --- | --- |
| | Ag | Mf density | DOT | Ag | Mf density | DOT | Ag | Mf density | DOT |
| F | NEG | . | . | NEG | . | . | NEG | . | . |
| F | NEG | . | . | . | . | . | POS | 0 | YES |
| M | . | . | . | POS | 25 | . | NEG | . | . |
| M | . | . | . | POS | 142 | YES | NEG | . | . |
| M | . | . | . | POS | 50 | YES | POS | 0 | YES |
| M | . | . | . | POS | 550 | YES | POS | 0 | YES |
| M | . | . | . | POS | 30 | YES | POS | 0 | YES |
| M | . | . | . | POS | 125 | YES | POS | 0 | YES |
| M | . | . | . | POS | 175 | . | POS | 0 | YES |
| M | . | . | . | POS | 983 | . | POS | 0 | YES |
| M | . | . | . | POS | 1700 | YES | POS | 0 | YES |
| M | . | . | . | POS | 2888 | YES | POS | 0 | . |

*DOT = directly observed treatment with triple-drug therapy, Ag = antigen, Mf = microfilaria, “.” = Did not participate or not tested/treated. Purple = Ag-positive, orange = Mf-positive, green = Ag-negative or Mf-negative, blue = received DOT following survey.*

**Supplementary Table S5.** Changes in microfilaria (Mf) density (Mf/mL) among 62 index participants in Samoa who were Mf-positive and received directly observed triple-drug treatment (IDA) in 2023 and/or 2024.

| Mf density in 2023 | Mf density in 2024 | Mf density in 2025 |
| --- | --- | --- |
| 4100 | . | 122 |
| 3958 | . | 197 |
| 2783 | . | 0 |
| 2775 | . | 469 |
| 2592 | . | 0 |
| 2400 | . | 0 |
| 1708 | . | 0 |
| 1392 | . | 81 |
| 1300 | . | 0 |
| 1133 | . | 0 |
| 942 | . | 283 |
| 842 | 125 | 6 |
| 800 | . | 0 |
| 700 | . | 6 |
| 633 | . | 0 |
| 517 | . | 167 |
| 358 | . | 0 |
| 358 | 0 | 0 |
| 333 | . | 8 |
| 283 | . | 0 |
| 250 | . | 8 |
| 192 | 0 | 19 |
| 192 | . | 25 |
| 150 | . | 0 |
| 133 | . | 0 |
| 133 | 0 | 0 |
| 125 | . | 0 |
| 125 | . | 0 |
| 125 | . | 0 |
| 108 | 42 | 14 |
| 108 | . | 0 |
| 92 | . | 0 |
| 92 | . | 0 |
| 92 | . | 0 |
| 83 | 50 | 0 |
| 83 | . | 0 |
| 75 | . | 0 |
| 58 | . | 0 |
| 58 | . | 0 |

Continued over page

Supplementary Table S5 (continued)

| Mf density in 2023 | Mf density in 2024 | Mf density in 2025 |
| --- | --- | --- |
| 50 | 0 | 0 |
| 50 | . | 0 |
| 42 | 0 | 0 |
| 42 | 0 | 0 |
| 33 | . | 0 |
| 25 | . | 0 |
| 17 | . | 0 |
| 8 | . | 0 |
| 8 | . | 0 |
| 8 | . | 0 |
| . | 108 | 72 |
| . | 550 | 0 |
| . | 142 | 0 |
| . | 1700 | 0 |
| . | 2888 | 0 |
| . | 8 | 22 |
| . | 142 | 3 |
| . | 50 | 0 |
| . | 30 | 0 |
| . | 125 | 0 |
| . | 6633 | 39 |
| . | 25 | 6 |
| . | 350 | 6 |

“.” = Not tested that year.
